# Sleepless nights: Caregiver burden among DLB patients with nighttime behaviors in the PACE-DLB Cohort

**DOI:** 10.64898/2026.11.25.26368747

**Authors:** Jesse S. Cohen, Zhigang Li, Tingchang Wang, Melissa J. Armstrong

## Abstract

**Background:** Nighttime behaviors in dementia with Lewy bodies (DLB) may increase caregiver burden by disrupting sleep and respite.

**Objective:** To examine associations between nighttime-behavior severity, caregiver burden, caregiving time, and caregiver well-being in moderate-to-advanced DLB.

**Methods:** We analyzed baseline data from 188 patient-caregiver dyads in the multicenter PACE-DLB cohort. Nighttime behaviors were categorized as mild/absent or moderate/severe using the Neuropsychiatric Inventory Questionnaire. Caregiver burden was assessed using the shortened Zarit Burden Interview (sZBI). Secondary outcomes included caregiving time and well-being. Group comparisons and exploratory multivariable regression were performed.

**Results:** Moderate-to-severe nighttime behaviors were reported in 117 individuals (62.2%). Caregivers in this group reported more hours on duty daily (median 24 [IQR 15–24] vs 13 [6–24]; p=0.004), more time in the same room (6 vs 3 hours/day; p=0.011), and greater burden (median sZBI 21 [13–26] vs 18 [12–21]; p=0.015). Exploratory comparisons identified differences in prioritizing care recipients’ needs (p=0.046) and caregiver sleep disruption (p=0.010). After adjustment for other neuropsychiatric symptoms and patient characteristics, the nighttime-behavior association was attenuated (β=1.5, 95% CI −0.93 to 3.9; p=0.20), whereas anxiety remained associated with greater burden (β=3.5, 95% CI 1.2–5.9; p=0.004).

**Conclusions:** Nighttime behaviors were associated with greater caregiver burden and caregiving demands in unadjusted analyses. Although the adjusted burden association was attenuated, nighttime behaviors may impose distinct challenges through increased supervision and disrupted caregiver sleep. Further studies are needed to determine whether interventions targeting nighttime behaviors can reduce caregiving burden.

## Introduction

Sleep disturbances are common among individuals with dementia with Lewy bodies (DLB), occurring in up to 90% of patients^1^. Prior studies have linked neuropsychiatric symptoms in DLB with greater caregiver burden^2-5^. However, less is known about the impacts of nighttime behaviors on caregivers of persons living with DLB. Nighttime behaviors may be particularly burdensome because they can extend caregiving responsibilities into periods otherwise available for sleep and respite, potentially contributing to caregiver sleep disruption, reduced personal time, exhaustion, and burnout. Identifying modifiable contributors to caregiver burden is clinically important given the substantial effects of DLB on care partners^6^ and the broader costs associated with intensive informal caregiving^7^.

Prior studies investigating the impact of nighttime behaviors on caregivers have focused on Alzheimer’s disease (AD) populations. For example, in one study of AD patient-caregiver dyads, nighttime behaviors were associated with the largest increase in Zarit Burden Interview scores among the 12 neuropsychiatric symptom domains assessed^8^. Sleep disturbances have similarly been identified as a major source of caregiver distress in primary care dementia populations^9^. These findings may be especially relevant to dementia with Lewy bodies (DLB), in which sleep disturbances are more prevalent than in AD^10^, yet the relationship between nighttime behaviors and caregiver burden remains comparatively understudied.

PACE-DLB is a longitudinal cohort of patient-caregiver dyads with moderate-to-advanced DLB. Prior analysis of baseline PACE-DLB data demonstrated that greater overall neuropsychiatric symptom burden was associated with greater caregiver burden^5^, consistent with previous studies. These findings raise the possibility that specific neuropsychiatric symptoms may contribute disproportionately to caregiver burden and may provide more actionable targets for intervention.

In this study, we build on these initial findings by examining the association between nighttime behaviors and granular measures of caregiver burden. Although the effects of patient nighttime disturbances on caregiver sleep and well-being have been studied extensively in Alzheimer’s disease^11-20^, corresponding data in DLB remain limited. We therefore used baseline PACE-DLB data to compare caregiver burden, caregiving time, and caregiver well-being between dyads with moderate-to-severe nighttime behaviors and those with mild or absent nighttime behaviors. We hypothesized that moderate-to-severe nighttime behaviors would be associated with greater caregiver burden and greater caregiving demands, including disruption of caregiver sleep.

## Methods

### Study design and recruitment

This study analyzed baseline data from the PACE-DLB (Predicting ACcurately End-of-Life in Dementia with Lewy Bodies and Promoting Quality End-of-Life Experiences) study (NCT04829656)^21^. PACE-DLB was a multi-center longitudinal observational cohort study recruiting participants from five Lewy Body Dementia Association (LBDA) Research Centers of Excellence in the United States (University of Florida, University of

Michigan, Mayo Clinic-Rochester, University of Virginia, University of Miami) and via a virtual recruitment effort. Virtual recruitment was achieved via the LBDA, Lewy Body Dementia Research Center, ClinicalTrials.gov, Alzheimer’s Association Trial Match, and Fox Trial Finder, as well as via advertising in caregiver newsletters, support group presentations, and community neurologists who shared recruitment materials with their patients.

### Study participants

The following inclusion criteria were used for enrollment: (1) patient with a clinical diagnosis of DLB (as reported by patient, caregiver, or clinician and confirmed with a Lewy Body Composite Risk Score (LBCRS) ≥3)^22^, (2) patient and primary informal caregiver willing to participate as a dyad, (3) U.S. residents, (4) patient with at least moderate severity dementia as assessed by the Quick Dementia Rating System (QDRS, score >12 or score ≥2 on at least 3 of the 10 domains)^23^, (5) patient expected to live at least 6 months, and (6) caregiver Telephone Interview for Cognitive Status (TICS) score of >31 to ensure that the caregiver was able to reliably complete study visits^24^. The participating caregiver was defined as the person providing the majority of the patient’s informal care (whether the individual with DLB was living at home or in a facility) and attending the majority of the patient’s clinical visits.

### Standard Protocol Approvals, Registrations, and Patient Consents

The study was posted on ClinicalTrials.gov (NCT04829656) and approved by the University of Florida institutional review board (IRB202001438). Caregivers provided written informed consent for their own participation. Patients provided consent or assent with additional consent from a legally authorized representative.

### Study measures

Study assessments and data collection procedures have been described in detail previously^6,21^. All study measures for the current analysis were caregiver-completed. Demographics were collected for both the patient and caregiver. Years spent caregiving, the number of hours per day that caregivers considered themselves to be “on duty” for caregiving, and the relationship of the caregiver to the patient were recorded.

#### Caregiver measures

Caregiver burden, the primary outcome, was assessed using the shortened Zarit Burden Interview (sZBI; range 0–48), with higher scores reflecting greater perceived burden^25,26^. The Carer Well-Being and Support Questionnaire (CWS) evaluated caregiver well-being and satisfaction with available support using five- and four-level response categories, respectively^27^.

#### Patient measures

Neuropsychiatric symptoms were evaluated using the Neuropsychiatric Inventory Questionnaire (NPI-Q)^28,29^, which assesses the presence, severity, and associated caregiver distress of 12 behavioral domains. Nighttime behaviors were identified using item 11, which asks whether the patient “awaken[s] you during the night, rise[s] too early in the morning, or take[s] excessive naps during the day.”

Cognitive fluctuations were assessed using the Mayo Fluctuations Scale (MFS), a four-item caregiver-reported measure of cognitive and alertness fluctuations (score range 0–4), with higher scores indicating more fluctuation symptoms^30^. Daytime sleepiness was evaluated using the Epworth Sleepiness Scale^31^, and symptoms suggestive of REM sleep behavior disorder were identified using item 9 of the Lewy Body Composite Risk Score (LBCRS)^22^. Parkinsonism was quantified using the sum of LBCRS items 1–4, encompassing bradykinesia, rigidity, postural instability, and rest tremor^22^. Cognitive impairment was characterized using the Quick Dementia Rating System (QDRS)^23^, from which Clinical Dementia Rating Sum of Boxes (CDR-SB)^32^ is reliably estimated.

Functional dependence was assessed using seven activities of daily living from the Advanced Dementia Prognostic Tool (ADEPT): bed mobility, transfers, locomotion, dressing, eating, toileting, and personal hygiene. Each activity was scored from 0 (independent) to 4 (completely dependent), yielding a total dependence score ranging from 0 to 28^33,34^. Additional clinical characteristics included autonomic symptoms assessed using the National Alzheimer’s Coordinating Center Autonomic Symptoms Checklist,^35^ medical comorbidity via the Charlson Comorbidity Index^36^, and medication use.

### Study visits

While PACE-DLB was designed a hybrid (in-person and virtual) study, most study visits were completed virtually after the grant was funded during the pandemic. Virtual study visits were completed by phone or HIPAA-compliant videoconferencing. Coordinators administered measures verbally to caregivers. Visits were completed over multiple days if needed. Data were directly entered into electronic case report forms in REDCap (Research Electronic Data Capture) tools hosted at the University of Florida^37,38^.

### Statistical Analysis

Because relatively few participants had no nighttime behaviors and mild symptoms were considered less likely to be clinically disruptive, participants were categorized by symptom severity. Those reporting moderate or severe symptoms (NPI-Q item 11 severity score ≥2) were classified as the moderate-to-severe NTB group, whereas participants with mild or absent symptoms were classified as the mild/absent NTB group. The primary outcome was caregiver burden measured by the sZBI. Secondary analyses examined patient clinical characteristics, caregiver characteristics and caregiving time, caregiver psychological outcomes, and individual domains of caregiver well-being.

Patient and caregiver characteristics were summarized separately according to nighttime-behavior severity group. Continuous variables were reported as mean and standard deviation (SD) or median and interquartile range (IQR), as appropriate, and categorical variables as frequency and percentage. Age was compared between groups using Welch two-sample t tests. Other continuous or ordinal variables, including years since diagnosis, fluctuation severity, Epworth Sleepiness Scale score, neuropsychiatric symptom burden, activities of daily living, medication burden, years spent caregiving, daily caregiving hours, and hours spent in the same room as the individual with DLB, were compared using Wilcoxon rank-sum tests. Categorical variables were compared using Pearson chi-square tests or Fisher exact tests when expected cell counts were small.

The primary comparison of caregiver burden between the moderate-to-severe and mild/absent NTB groups was performed using the Wilcoxon rank-sum test, with sZBI scores summarized as median and IQR. Responses to individual items of the Carer Well-Being and Support Questionnaire were examined across the original five response categories (“not at all,” “a little,” “moderately,” “quite a bit,” and “a lot”), and response distributions were compared between nighttime-behavior severity groups using Pearson chi-square or Fisher exact tests as appropriate.

Given the observed greater burden of other neuropsychiatric symptoms among individuals with moderate-to-severe nighttime behaviors, we conducted exploratory analyses to determine which individual NPI-Q symptom domains were most strongly associated with sZBI scores. For each of the 12 NPI-Q domains, participants were classified as having moderate-to-severe symptoms (severity score ≥2) or mild/absent symptoms, as was done for nighttime behaviors in the primary analysis. Unadjusted linear regression was used to estimate differences in sZBI scores between these groups. To account for multiple comparisons across the 12 NPI-Q domains, p-values were adjusted using the Benjamini-Hochberg false discovery rate (FDR) procedure.

An exploratory multivariable linear regression model was subsequently used to assess the association between nighttime-behavior severity and caregiver burden after accounting for other individual neuropsychiatric symptoms and patient characteristics. The model included moderate-to-severe nighttime behaviors, anxiety, disinhibition, agitation/aggression, and irritability/lability, each dichotomized using the same NPI-Q severity threshold. The four additional symptom domains were selected based on their associations with sZBI in the univariate analyses after FDR correction. The model also adjusted for patient age, sex, functional dependence (ADEPT ADL score), and cognitive fluctuation severity. Caregiving hours were excluded because they may lie downstream of nighttime behaviors. Regression coefficients (β), 95% confidence intervals (CIs), and p-values were reported.

All statistical tests were two-sided, with p<0.05 considered statistically significant. The comparison of sZBI scores between the moderate-to-severe and mild/absent NTB groups was the primary analysis. All other between-group comparisons were considered exploratory. Because these secondary analyses were hypothesis-generating, *p*-values were not adjusted for multiple comparisons, except for the analysis of univariable NPI-Q symptom domain associations with caregiver burden, as previously mentioned. Analyses were performed in R version 4.5.2^39^ using the tidyverse^40^ and gtsummary^41^ packages.

### Data Availability

The quantitative data supporting the findings of this study are openly available in Zenodo at DOI https://doi.org/10.5281/zenodo.23168177.

## Results

### Participant and caregiver demographics

189 dyads completed baseline visits but one was missing the sZBI, leaving 188 dyads for the current analysis, of whom 117 (62.2%) individuals with DLB had moderate-to-severe nighttime behaviors and 71 (37.8%) had mild or absent nighttime behaviors. Patient demographic characteristics were generally similar between groups (Table 1). Mean age was 75.4 ± 8.0 years in the moderate-to-severe NTB group and 74.1 ± 7.4 years in the mild/absent NTB group (p=0.273), with no differences by race (p=0.479) or educational attainment (p=0.257). Male sex was less common in the moderate-to-severe NTB group (73.5% vs 85.9%, p=0.046).

**Table 1:**
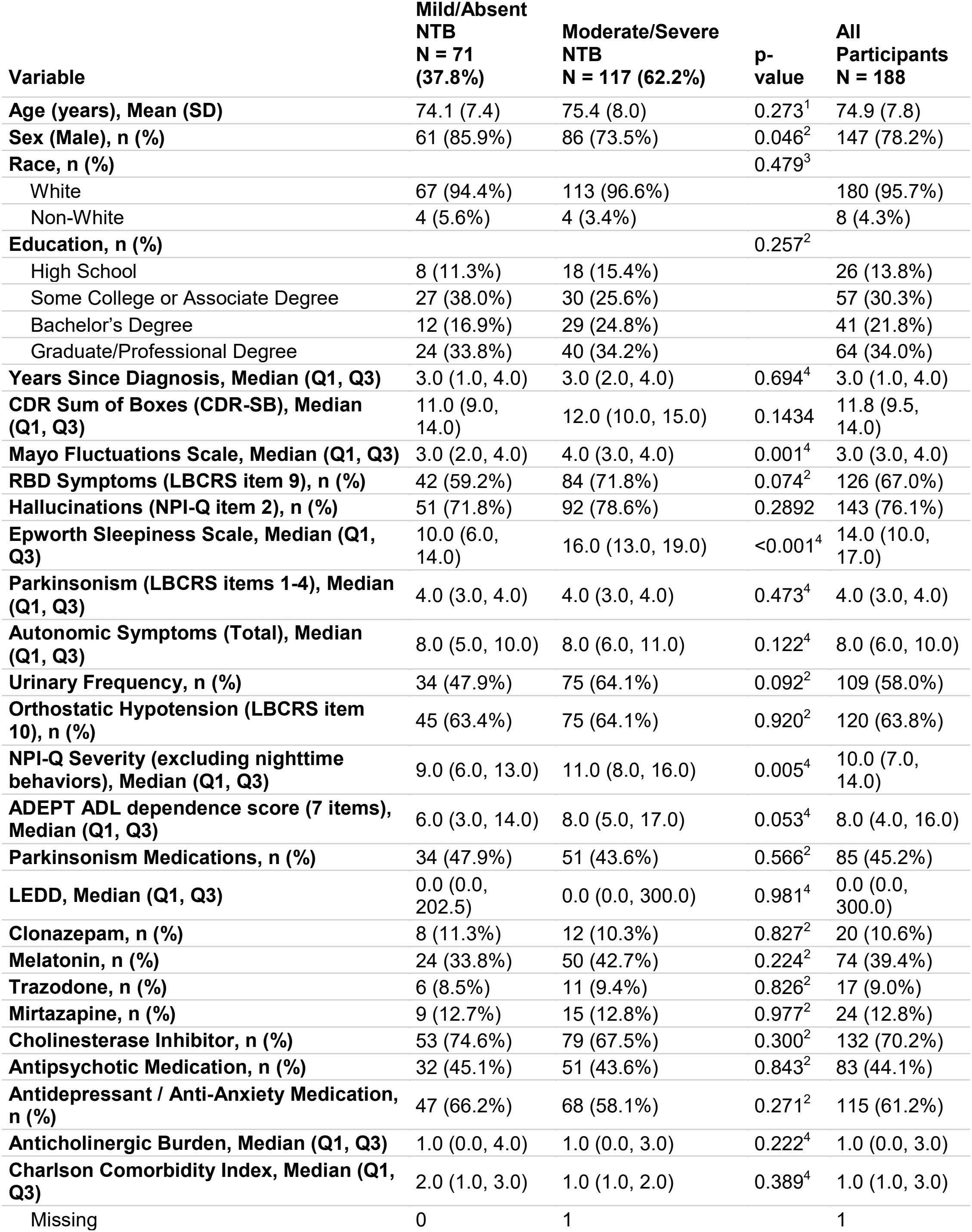
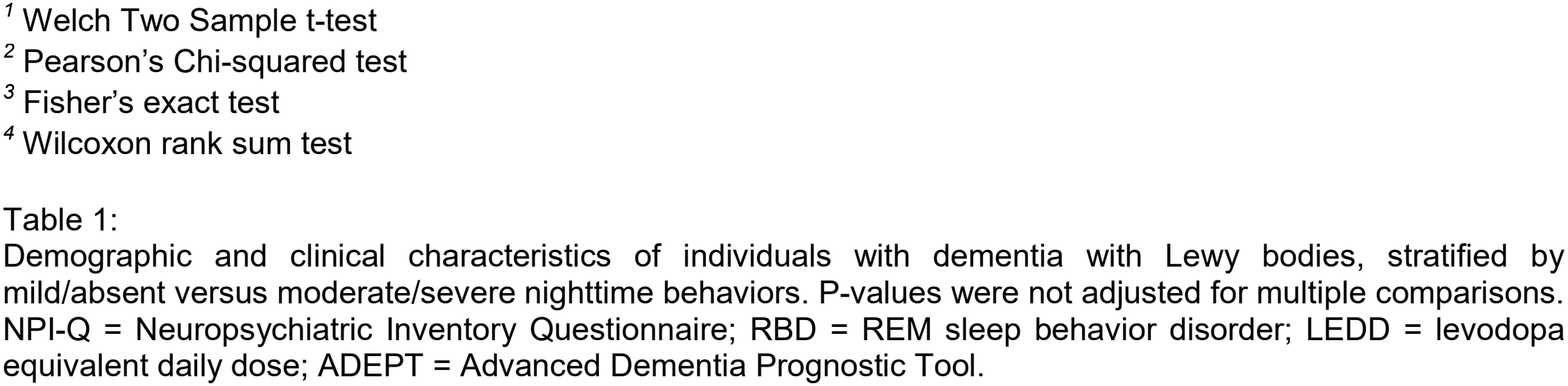
Patient Characteristics by Nighttime-Behavior Severity.

| **Variable** | **Mild/Absent NTB<br>N = 71 (37.8%)** | **Moderate/Severe NTB<br>N = 117 (62.2%)** | **p-value** | **All Participants<br>N = 188** |
|---|---|---|---|---|
| **Age (years), Mean (SD)** | 74.1 (7.4) | 75.4 (8.0) | 0.273<sup>1</sup> | 74.9 (7.8) |
| **Sex (Male), n (%)** | 61 (85.9%) | 86 (73.5%) | 0.046<sup>2</sup> | 147 (78.2%) |
| **Race, n (%)** |  |  | 0.479<sup>3</sup> |  |
| White | 67 (94.4%) | 113 (96.6%) |  | 180 (95.7%) |
| Non-White | 4 (5.6%) | 4 (3.4%) |  | 8 (4.3%) |
| **Education, n (%)** |  |  | 0.257<sup>2</sup> |  |
| High School | 8 (11.3%) | 18 (15.4%) |  | 26 (13.8%) |
| Some College or Associate Degree | 27 (38.0%) | 30 (25.6%) |  | 57 (30.3%) |
| Bachelor’s Degree | 12 (16.9%) | 29 (24.8%) |  | 41 (21.8%) |
| Graduate/Professional Degree | 24 (33.8%) | 40 (34.2%) |  | 64 (34.0%) |
| **Years Since Diagnosis, Median (Q1, Q3)** | 3.0 (1.0, 4.0) | 3.0 (2.0, 4.0) | 0.694<sup>4</sup> | 3.0 (1.0, 4.0) |
| **CDR Sum of Boxes (CDR-SB), Median (Q1, Q3)** | 11.0 (9.0, 14.0) | 12.0 (10.0, 15.0) | 0.1434 | 11.8 (9.5, 14.0) |
| **Mayo Fluctuations Scale, Median (Q1, Q3)** | 3.0 (2.0, 4.0) | 4.0 (3.0, 4.0) | 0.001<sup>4</sup> | 3.0 (3.0, 4.0) |
| **RBD Symptoms (LBCRS item 9), n (%)** | 42 (59.2%) | 84 (71.8%) | 0.074<sup>2</sup> | 126 (67.0%) |
| **Hallucinations (NPI-Q item 2), n (%)** | 51 (71.8%) | 92 (78.6%) | 0.2892 | 143 (76.1%) |
| **Epworth Sleepiness Scale, Median (Q1, Q3)** | 10.0 (6.0, 14.0) | 16.0 (13.0, 19.0) | <0.001<sup>4</sup> | 14.0 (10.0, 17.0) |
| **Parkinsonism (LBCRS items 1-4), Median (Q1, Q3)** | 4.0 (3.0, 4.0) | 4.0 (3.0, 4.0) | 0.473<sup>4</sup> | 4.0 (3.0, 4.0) |
| **Autonomic Symptoms (Total), Median (Q1, Q3)** | 8.0 (5.0, 10.0) | 8.0 (6.0, 11.0) | 0.122<sup>4</sup> | 8.0 (6.0, 10.0) |
| **Urinary Frequency, n (%)** | 34 (47.9%) | 75 (64.1%) | 0.092<sup>2</sup> | 109 (58.0%) |
| **Orthostatic Hypotension (LBCRS item 10), n (%)** | 45 (63.4%) | 75 (64.1%) | 0.920<sup>2</sup> | 120 (63.8%) |
| **NPI-Q Severity (excluding nighttime behaviors), Median (Q1, Q3)** | 9.0 (6.0, 13.0) | 11.0 (8.0, 16.0) | 0.005<sup>4</sup> | 10.0 (7.0, 14.0) |
| **ADEPT ADL dependence score (7 items), Median (Q1, Q3)** | 6.0 (3.0, 14.0) | 8.0 (5.0, 17.0) | 0.053<sup>4</sup> | 8.0 (4.0, 16.0) |
| **Parkinsonism Medications, n (%)** | 34 (47.9%) | 51 (43.6%) | 0.566<sup>2</sup> | 85 (45.2%) |
| **LEDD, Median (Q1, Q3)** | 0.0 (0.0, 202.5) | 0.0 (0.0, 300.0) | 0.981<sup>4</sup> | 0.0 (0.0, 300.0) |
| **Clonazepam, n (%)** | 8 (11.3%) | 12 (10.3%) | 0.827<sup>2</sup> | 20 (10.6%) |
| **Melatonin, n (%)** | 24 (33.8%) | 50 (42.7%) | 0.224<sup>2</sup> | 74 (39.4%) |
| **Trazodone, n (%)** | 6 (8.5%) | 11 (9.4%) | 0.826<sup>2</sup> | 17 (9.0%) |
| **Mirtazapine, n (%)** | 9 (12.7%) | 15 (12.8%) | 0.977<sup>2</sup> | 24 (12.8%) |
| **Cholinesterase Inhibitor, n (%)** | 53 (74.6%) | 79 (67.5%) | 0.300<sup>2</sup> | 132 (70.2%) |
| **Antipsychotic Medication, n (%)** | 32 (45.1%) | 51 (43.6%) | 0.843<sup>2</sup> | 83 (44.1%) |
| **Antidepressant / Anti-Anxiety Medication, n (%)** | 47 (66.2%) | 68 (58.1%) | 0.271<sup>2</sup> | 115 (61.2%) |
| **Anticholinergic Burden, Median (Q1, Q3)** | 1.0 (0.0, 4.0) | 1.0 (0.0, 3.0) | 0.222<sup>4</sup> | 1.0 (0.0, 3.0) |
| **Charlson Comorbidity Index, Median (Q1, Q3)** | 2.0 (1.0, 3.0) | 1.0 (1.0, 2.0) | 0.389<sup>4</sup> | 1.0 (1.0, 3.0) |
| Missing | 0 | 1 |  | 1 |

<sup>*1*</sup> Welch Two Sample t-test
<sup>*2*</sup> Pearson’s Chi-squared test
<sup>*3*</sup> Fisher’s exact test
<sup>*4*</sup> Wilcoxon rank sum test
P-values were not adjusted for multiple comparisons. NPI-Q = Neuropsychiatric Inventory Questionnaire; RBD = REM sleep behavior disorder; LEDD = levodopa equivalent daily dose; ADEPT = Advanced Dementia Prognostic Tool.

Caregiver demographic characteristics were also similar between groups (Table 2). Mean caregiver age was 67.7 ± 8.9 years in the moderate-to-severe NTB group and 67.2 ± 10.3 years in the mild/absent NTB group (p=0.710). Most caregivers were female (85.6%) and spouses of the individual with DLB (80.9%), with no significant differences in caregiver sex, race, ethnicity, educational attainment, or relationship to the patient between groups (all p>0.05). The majority of individuals with DLB lived at home (87.8%), and 85.1% lived with their caregiver, with no significant differences in living arrangements between groups. Median duration of caregiving was 3.0 years (IQR 2.0–5.0) in both groups (p=0.443).

**Table 2:**
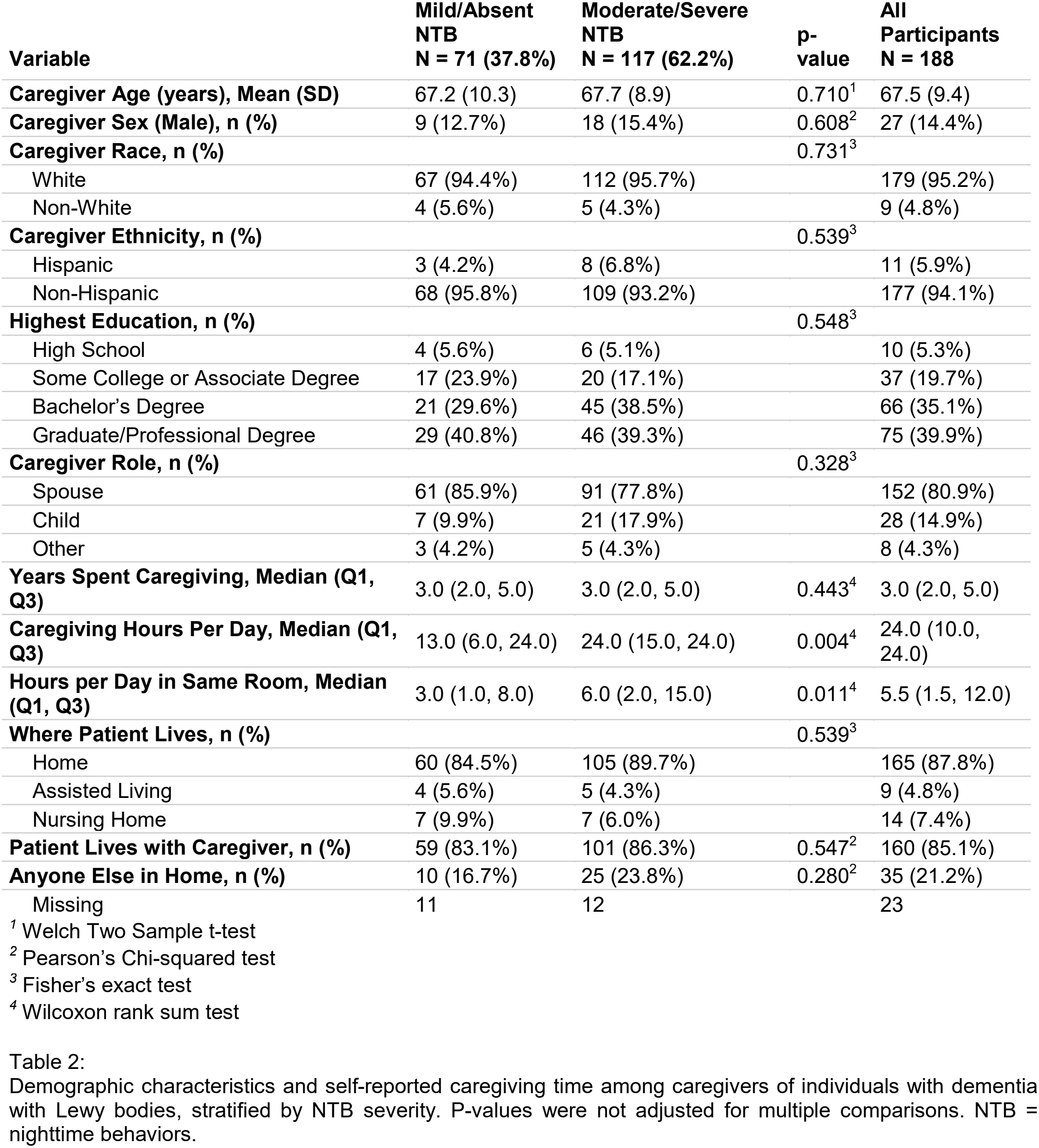
Caregiver Characteristics and Caregiving Time.

| **Variable** | **Mild/Absent NTB<br>N = 71 (37.8%)** | **Moderate/Severe NTB<br>N = 117 (62.2%)** | **p-value** | **All Participants<br>N = 188** |
|---|---|---|---|---|
| **Caregiver Age (years), Mean (SD)** | 67.2 (10.3) | 67.7 (8.9) | 0.710<sup>1</sup> | 67.5 (9.4) |
| **Caregiver Sex (Male), n (%)** | 9 (12.7%) | 18 (15.4%) | 0.608<sup>2</sup> | 27 (14.4%) |
| **Caregiver Race, n (%)** |  |  | 0.731<sup>3</sup> |  |
| White | 67 (94.4%) | 112 (95.7%) |  | 179 (95.2%) |
| Non-White | 4 (5.6%) | 5 (4.3%) |  | 9 (4.8%) |
| **Caregiver Ethnicity, n (%)** |  |  | 0.539<sup>3</sup> |  |
| Hispanic | 3 (4.2%) | 8 (6.8%) |  | 11 (5.9%) |
| Non-Hispanic | 68 (95.8%) | 109 (93.2%) |  | 177 (94.1%) |
| **Highest Education, n (%)** |  |  | 0.548<sup>3</sup> |  |
| High School | 4 (5.6%) | 6 (5.1%) |  | 10 (5.3%) |
| Some College or Associate Degree | 17 (23.9%) | 20 (17.1%) |  | 37 (19.7%) |
| Bachelor’s Degree | 21 (29.6%) | 45 (38.5%) |  | 66 (35.1%) |
| Graduate/Professional Degree | 29 (40.8%) | 46 (39.3%) |  | 75 (39.9%) |
| **Caregiver Role, n (%)** |  |  | 0.328<sup>3</sup> |  |
| Spouse | 61 (85.9%) | 91 (77.8%) |  | 152 (80.9%) |
| Child | 7 (9.9%) | 21 (17.9%) |  | 28 (14.9%) |
| Other | 3 (4.2%) | 5 (4.3%) |  | 8 (4.3%) |
| **Years Spent Caregiving, Median (Q1, Q3)** | 3.0 (2.0, 5.0) | 3.0 (2.0, 5.0) | 0.443<sup>4</sup> | 3.0 (2.0, 5.0) |
| **Caregiving Hours Per Day, Median (Q1, Q3)** | 13.0 (6.0, 24.0) | 24.0 (15.0, 24.0) | 0.004<sup>4</sup> | 24.0 (10.0, 24.0) |
| **Hours per Day in Same Room, Median (Q1, Q3)** | 3.0 (1.0, 8.0) | 6.0 (2.0, 15.0) | 0.011<sup>4</sup> | 5.5 (1.5, 12.0) |
| **Where Patient Lives, n (%)** |  |  | 0.539<sup>3</sup> |  |
| Home | 60 (84.5%) | 105 (89.7%) |  | 165 (87.8%) |
| Assisted Living | 4 (5.6%) | 5 (4.3%) |  | 9 (4.8%) |
| Nursing Home | 7 (9.9%) | 7 (6.0%) |  | 14 (7.4%) |
| **Patient Lives with Caregiver, n (%)** | 59 (83.1%) | 101 (86.3%) | 0.547<sup>2</sup> | 160 (85.1%) |
| **Anyone Else in Home, n (%)** | 10 (16.7%) | 25 (23.8%) | 0.280<sup>2</sup> | 35 (21.2%) |
| Missing | 11 | 12 |  | 23 |

<sup>*1*</sup> Welch Two Sample t-test
<sup>*2*</sup> Pearson’s Chi-squared test
<sup>*3*</sup> Fisher’s exact test
<sup>*4*</sup> Wilcoxon rank sum test

### Clinical characteristics according to nighttime-behavior severity

Individuals with moderate-to-severe nighttime behaviors had higher Mayo Fluctuations Scale scores than those with mild or absent nighttime behaviors (median 4.0 [IQR 3.0–4.0] vs 3.0 [2.0–4.0], p=0.001) and greater daytime sleepiness on the Epworth Sleepiness Scale (16.0 [13.0–19.0] vs 10.0 [6.0–14.0], p<0.001). The moderate-to-severe NTB group also had greater neuropsychiatric symptom burden after excluding the NPI-Q nighttime-behavior item (11.0 [8.0–16.0] vs 9.0 [6.0–13.0], p=0.005). ADL dependence was numerically higher in the moderate-to-severe NTB group (median 8.0 [5.0–17.0] vs 6.0 [3.0–14.0]), although the between-group comparison was not significant (p=0.053). Similarly, symptoms suggestive of REM sleep behavior disorder were more frequently reported in the moderate-to-severe NTB group (71.8% vs 59.2%), although this difference was not statistically significant (p=0.074). There were no significant differences in years since DLB diagnosis, REM sleep behavior disorder symptoms, hallucinations, parkinsonism, autonomic symptoms, comorbidity burden, or medication use.

### Nighttime-behavior severity and caregiver outcomes

Caregiver burden, the primary outcome, was greater among caregivers of individuals with moderate-to-severe nighttime behaviors (median sZBI 21, IQR 13-26) than among those caring for individuals with mild or absent nighttime behaviors (median sZBI 18, IQR 12-21, p=0.015 [Wilcoxon ranked sum]) (Figure 1).

**Figure 1.**
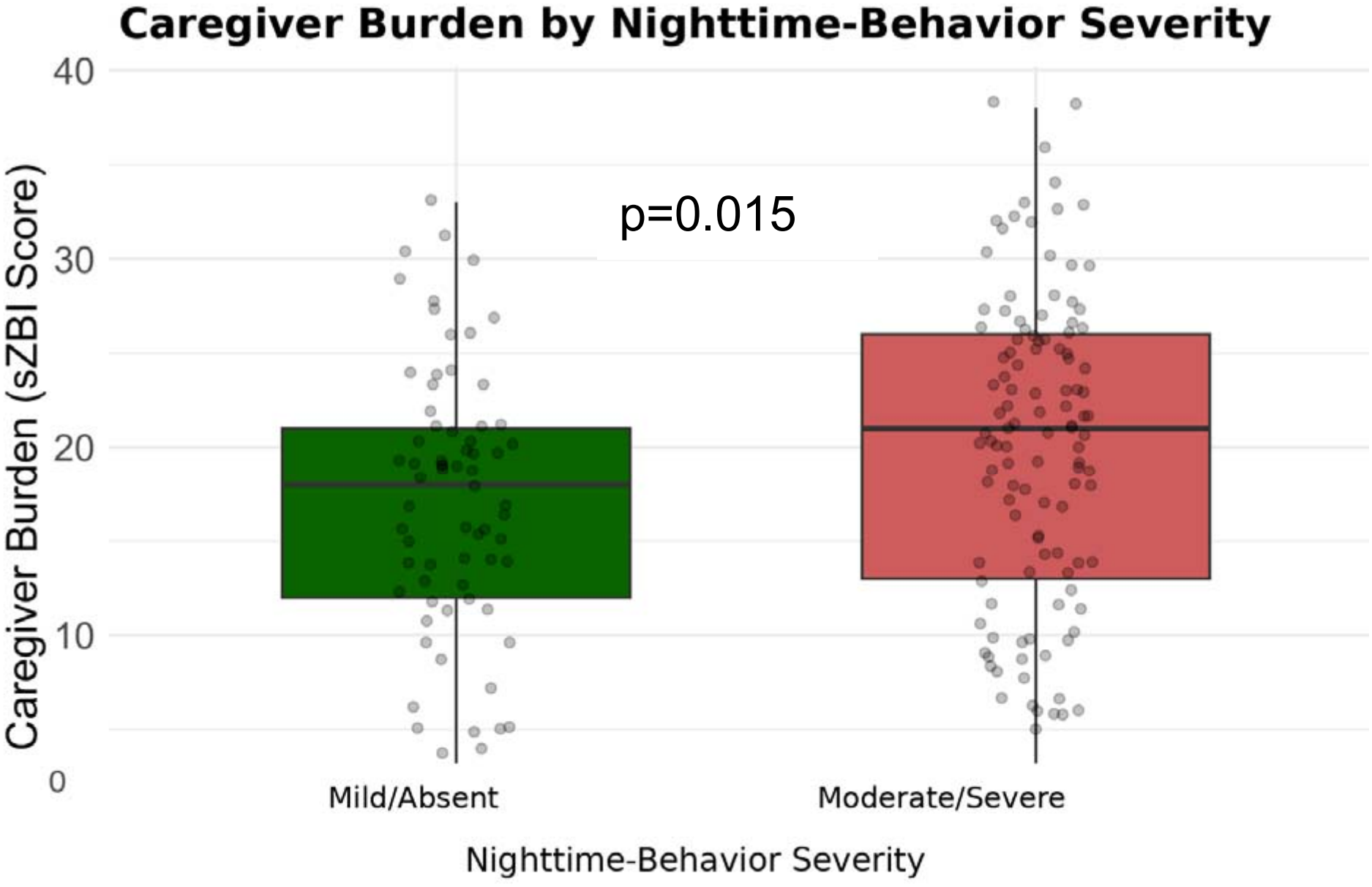
Caregiver burden according to nighttime-behavior severity in dementia with Lewy bodies. Caregiver burden, measured using the shortened Zarit Burden Interview (sZBI), was greater among caregivers of individuals with moderate-to-severe nighttime behaviors than among caregivers of individuals with mild or absent nighttime behaviors. Median sZBI scores were 21 (IQR, 13-26) in the moderate-to-severe NTB group and 18 (IQR, 12-21) in the mild/absent NTB group (p=0.015, Wilcoxon rank-sum test). Boxes represent the interquartile range, horizontal lines represent the median, whiskers extend to the most extreme values within 1.5 x IQR, and individual points represent participants.

Caregivers of individuals with moderate-to-severe nighttime behaviors reported more hours on duty for caregiving (p=0.004) and more time spent in the same room as the individual with DLB (p=0.011; Table 2, Figure 2).

**Figure 2.**
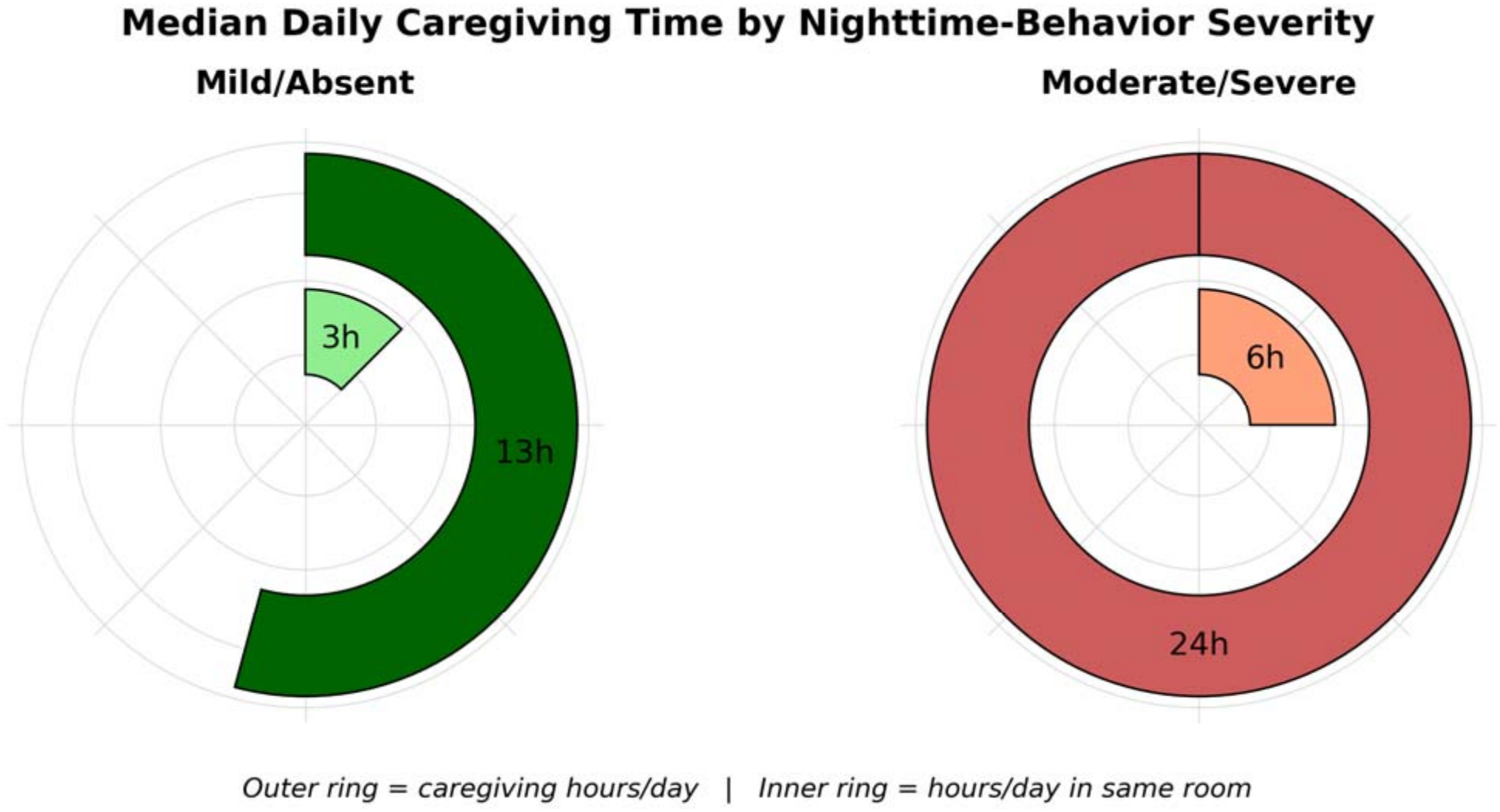
Daily hours on duty for caregiving according to nighttime-behavior severity in dementia with Lewy bodies. Median daily hours spent caregiving and in the same room as the individual with DLB, shown as fractions of a 24-hour day. Outer rings indicate median hours of caregiving (24 hours/day for moderate-to-severe NTB versus 13 hours/day for mild/absent NTB; p=0.004), and inner rings indicate median hours in the same room (6 versus 3 hours/day; p=0.011). The green and red palettes distinguish nighttime-behavior severity groups. The underlying comparisons used Wilcoxon rank-sum tests; rings show medians.

In exploratory analyses of individual caregiver well-being domains, response distributions differed between nighttime-behavior severity groups for putting the needs of the person cared for ahead of the caregiver’s own needs (p=0.046) and sleep disruption caused by the person with DLB keeping the caregiver awake at night (p=0.010; Figure 3; Supplementary Table S1). These analyses were not adjusted for multiple comparisons and should be considered exploratory.

**Figure 3.**
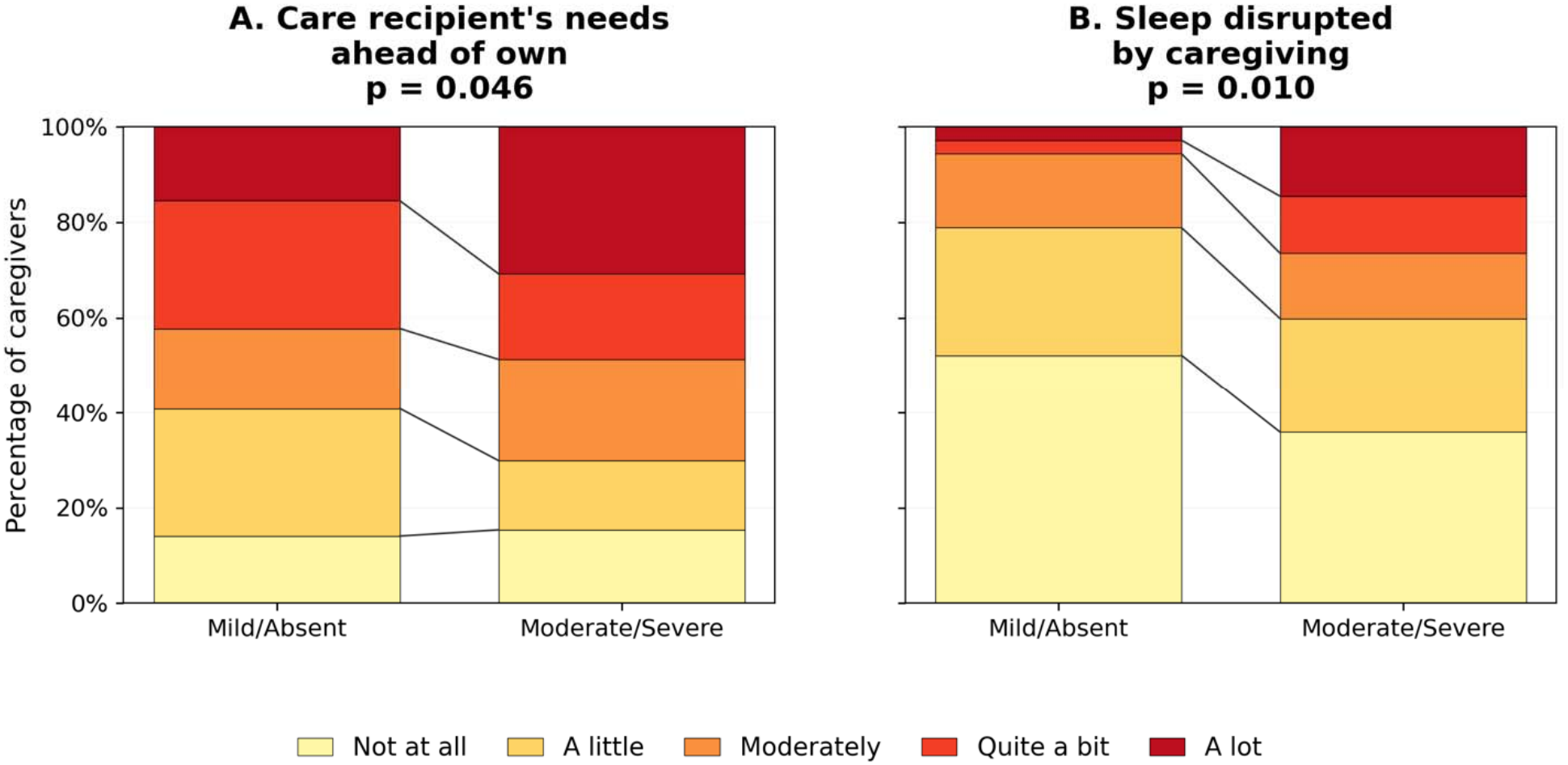
Caregiver well-being according to nighttime-behavior severity in dementia with Lewy bodies. Distribution of responses to two Carer Well-Being and Support Questionnaire items in the moderate-to-severe versus mild/absent nighttime-behavior groups: (A) putting the care recipient’s needs ahead of one’s own (p=0.046) and (B) sleep disrupted by the care recipient keeping the caregiver awake at night (p=0.010). Each colored segment represents the observed percentage selecting one of five response levels, from “not at all” to “a lot”; black lines join cumulative response-category boundaries between groups. Pearson chi-square tests were used. Comparisons were exploratory and were not adjusted for multiple testing.

### Exploratory and sensitivity analyses

Given the greater burden of other neuropsychiatric symptoms among individuals with moderate-to-severe nighttime behaviors, we next evaluated the strength of individual NPI-Q symptom domains with caregiver burden. In this exploratory analysis, moderate-to-severe anxiety demonstrated the largest association with caregiver burden (β=4.8, FDR-adjusted p=0.001), followed by disinhibition (β=4.0, p=0.027), agitation/aggression (β=3.9, p=0.014), and irritability/lability (β=3.8, p=0.014) (Supplementary Table S2). Moderate-to-severe nighttime behaviors were also associated with greater burden (β=2.9, FDR-adjusted p=0.041).

To evaluate whether the association between nighttime-behavior severity and caregiver burden persisted after accounting for potential confounders, we performed unadjusted and multivariable linear regression analyses. After adjustment for patient characteristics (age, sex, functional dependence, cognitive fluctuation severity) and statistically significant NPI-Q domains (moderate-to-severe anxiety, disinhibition, agitation/aggression, irritability/lability), the association was attenuated and was no longer statistically significant (β=1.5, 95% CI −0.93 to 3.9; p=0.20; Supplementary Table S3). Among the individual NPI-Q domains included in the adjusted model, only moderate-to-severe anxiety remained significantly associated with greater caregiver burden (β=3.5, 95% CI 1.2–5.9; p=0.004).

## Discussion

In this cross-sectional analysis of 188 patient-caregiver dyads from PACE-DLB, moderate-to-severe nighttime behaviors were observed in nearly two-thirds of individuals with DLB and were associated with greater caregiver burden. Compared with caregivers of individuals with mild or absent nighttime behaviors, caregivers of individuals with moderate-to-severe nighttime behaviors had higher sZBI scores, greater disruption of their own sleep, and greater caregiving time. Exploratory caregiver well-being analyses also identified differences in prioritizing the care recipient’s needs over the caregiver’s own needs.

Although moderate-to-severe nighttime behaviors were associated with greater caregiver burden in unadjusted analyses, this association was attenuated after accounting for other neuropsychiatric symptoms. Notably, only moderate-to-severe anxiety remained significantly associated with caregiver burden in the multivariable model. These findings suggest that the association between nighttime behaviors and overall caregiver burden may partly reflect broader neuropsychiatric symptom burden. Nevertheless, nighttime behaviors may impose additional caregiving demands, particularly relating to overall hours “on duty” and disruptions to caregiver sleep and personal time. Individuals with DLB who have nighttime behaviors *and* other neuropsychiatric symptoms may place distinct demands on their caregivers, as nighttime disruptions limit opportunities for respite from the caregiving demands of waking hours.

Our findings are consistent with and extend prior studies investigating the impact of nighttime behaviors on caregiver burden in dementia generally and DLB specifically. While neuropsychiatric symptoms are consistently the strongest care-recipient predictors of caregiver burden^42^, nighttime behaviors are especially burdensome. For example, in a comprehensive analysis of AD dyads, the presence of nighttime behavior produced the single largest increase in Zarit Burden Interview scores (13.3 points) of any of the twelve neuropsychiatric domains assessed^8^. Sleep disturbances have likewise been identified among the symptoms causing the greatest caregiver distress in primary care dementia populations^9^.

This issue may be particularly relevant in DLB, where sleep and nighttime disturbances are more common than AD: sleep disturbances are present in 49% of individuals with DLB (95% CI 37–61%; n = 65) vs 24% of individuals with AD (95% CI 16–33%; n = 310), according to a recent meta-analysis^10^. Correspondingly, 94% of DLB caregivers reported patient sleep disturbances as a stressor versus 40% of AD caregivers^43^. Separately, in a Japanese DLB cohort of 252 DLB patient-caregiver dyads, nighttime behavior was independently associated with caregiver burden in a multivariable model that included a range of patient, caregiver, and care-related factors (standardized β=0.138, p=0.020)^44^. Our results extend these observations to a well-characterized, prospectively enrolled U.S.-based moderate-advanced DLB cohort and demonstrate that the association between moderate-to-severe nighttime behaviors and caregiver burden extends across multiple caregiver domains including global burden, sleep disruption, and caregiving intensity.

The greater time commitment reported by caregivers of individuals with moderate-to-severe nighttime behaviors in our cohort emphasizes the practical consequences of these symptoms. Median hours on duty for caregiving was 24 hours/day in the moderate-to-severe NTB group compared with 13 hours/day in the mild/absent group, and median time spent in the same room was 6 versus 3 hours/day. These differences suggest that more severe nighttime behaviors may be associated not only with emotional burden but also with greater intensity of supervision, with caregivers needing to always be “on”. Furthermore, greater caregiving intensity has been associated with greater caregiver burden^45,46^. This may be particularly important because caregiver capacity is often the key determinant of whether individuals with advanced dementia can remain at home. Nocturnal problems have been frequently cited by caregivers as contributing to decisions to institutionalize older adults^47^. Interventions that reduce nighttime supervision requirements may therefore help support continued home care^48^.

### Clinical implications

Our findings highlight clinically significant nighttime behaviors as a potentially modifiable target for reducing caregiver burden in DLB. Emerging evidence supports non-pharmacological, dyadic approaches: the phase 3 DREAMS START trial demonstrated durable improvements in dementia-related sleep disturbance through a manualized, carer-delivered multicomponent intervention, with benefits on patient sleep sustained at 24 months^49,50^. Light therapy has shown small-to-medium effects on sleep and reductions in caregiver burden in dementia populations^51,52^. When REM sleep behavior disorder (RBD) is contributing to disruptive nighttime behaviors, targeted management, including modifying the bedroom environment and pharmacologic treatments^53^, could potentially improve caregiver burden. However, randomized trials of sleep interventions in DLB are limited^54,55^, and whether reducing nighttime behaviors reduces caregiving hours and burden has not been directly tested. Targeting nighttime behaviors may also most effectively reduce caregiver burden as part of a broader approach also addressing neuropsychiatric features.

### Limitations and future directions

The cross-sectional design precludes determination of temporal or causal relationships. Greater caregiver burden could influence the reporting or perception of nighttime behaviors, just as nighttime behaviors could increase burden. Nighttime behaviors were identified using the NPI-Q item asking whether the individual awakens the caregiver at night, rises too early, or takes excessive daytime naps, which combines several potentially distinct sleep-wake phenomena into a single measure. The study therefore cannot determine which specific nighttime (or daytime) behaviors are most burdensome or whether caregiver sleep disruption reflects patient awakenings, caregiver hypervigilance, or other factors. Since the nighttime-behavior measure explicitly asks about awakening the caregiver, this partially overlaps with the caregiver sleep-disruption outcome and potentially contributing to the observed association between these measures. The cohort consisted of individuals with moderate-to-advanced DLB, and the findings may not generalize to earlier disease stages.

Furthermore, like many DLB research cohorts, participants were predominantly male and had limited racial and ethnic diversity, which may further limit generalizability. In addition, both nighttime behaviors and several caregiver outcomes were based on caregiver report, introducing the possibility of shared-method bias. Finally, multiple secondary and caregiver well-being outcomes were examined without adjustment for multiple comparisons; therefore, the associations observed for individual caregiver well-being and caregiving-time measures should be considered exploratory and hypothesis-generating pending replication. Future work incorporating actigraphy or other objective sleep measures in both patients and caregivers could better characterize the temporal coupling between patient nighttime activity, caregiver awakenings, and subsequent caregiver burden.

### Conclusion

Moderate-to-severe nighttime behaviors were common among individuals with moderate-to-advanced DLB and were associated with greater caregiver burden, increased caregiving time, and disruptions to caregiver sleep and personal time. Although the association with overall caregiver burden was attenuated after adjustment for other neuropsychiatric symptoms, nighttime behaviors remain an important aspect of caregiving demands.

Future longitudinal and interventional studies should examine whether targeted management of nighttime disturbances and/or targeted overnight caregiver respite can improve caregiver well-being and reduce burden.

## Data Availability

All data produced are available online at

https://doi.org/10.5281/zenodo.23168177

