## Supplemental tables for "Sleepless nights: Caregiver burden among DLB patients with nighttime behaviors in the PACE-DLB Cohort"

Supplementary Table S3: CWS Well-Being Item Distributions by Nighttime-Behavior Severity

| **Variable** | **Mild/Absent** N = 71 (37.8%) | **Moderate/Severe** N = 117 (62.2%) | **p-value** | **All Participants** N = 188 |
| --- | --- | --- | --- | --- |
| **Not having enough time for yourself, n (%)** |  |  | 0.239^1^ |  |
| Not at all | 11 (15.5%) | 18 (15.4%) |  | 29 (15.4%) |
| A little | 23 (32.4%) | 29 (24.8%) |  | 52 (27.7%) |
| Moderately | 16 (22.5%) | 31 (26.5%) |  | 47 (25.0%) |
| Quite a bit | 15 (21.1%) | 17 (14.5%) |  | 32 (17.0%) |
| A lot | 6 (8.5%) | 22 (18.8%) |  | 28 (14.9%) |
| **Putting person cared for ahead of own needs, n (%)** |  |  | 0.046^1^ |  |
| Not at all | 10 (14.1%) | 18 (15.4%) |  | 28 (14.9%) |
| A little | 19 (26.8%) | 17 (14.5%) |  | 36 (19.1%) |
| Moderately | 12 (16.9%) | 25 (21.4%) |  | 37 (19.7%) |
| Quite a bit | 19 (26.8%) | 21 (17.9%) |  | 40 (21.3%) |
| A lot | 11 (15.5%) | 36 (30.8%) |  | 47 (25.0%) |
| **Not being able to take a break from caring, n (%)** |  |  | 0.283^1^ |  |
| Not at all | 13 (18.3%) | 17 (14.5%) |  | 30 (16.0%) |
| A little | 24 (33.8%) | 26 (22.2%) |  | 50 (26.6%) |
| Moderately | 14 (19.7%) | 28 (23.9%) |  | 42 (22.3%) |
| Quite a bit | 12 (16.9%) | 23 (19.7%) |  | 35 (18.6%) |
| A lot | 8 (11.3%) | 23 (19.7%) |  | 31 (16.5%) |
| **Not being able to plan for the future, n (%)** |  |  | 0.143^1^ |  |
| Not at all | 7 (9.9%) | 18 (15.4%) |  | 25 (13.3%) |
| A little | 14 (19.7%) | 11 (9.4%) |  | 25 (13.3%) |
| Moderately | 18 (25.4%) | 22 (18.8%) |  | 40 (21.3%) |
| Quite a bit | 13 (18.3%) | 31 (26.5%) |  | 44 (23.4%) |
| A lot | 19 (26.8%) | 35 (29.9%) |  | 54 (28.7%) |
| **Not being able to continue caregiving due to personal limits, n (%)** |  |  | 0.927^1^ |  |
| Not at all | 14 (19.7%) | 18 (15.4%) |  | 32 (17.0%) |
| A little | 19 (26.8%) | 36 (30.8%) |  | 55 (29.3%) |
| Moderately | 14 (19.7%) | 25 (21.4%) |  | 39 (20.7%) |
| Quite a bit | 9 (12.7%) | 13 (11.1%) |  | 22 (11.7%) |
| A lot | 15 (21.1%) | 25 (21.4%) |  | 40 (21.3%) |
| **Strains in relationship with person you care for, n (%)** |  |  | 0.192^2^ |  |
| Not at all | 37 (52.1%) | 40 (34.2%) |  | 77 (41.0%) |
| A little | 16 (22.5%) | 36 (30.8%) |  | 52 (27.7%) |
| Moderately | 11 (15.5%) | 21 (17.9%) |  | 32 (17.0%) |
| Quite a bit | 5 (7.0%) | 13 (11.1%) |  | 18 (9.6%) |
| A lot | 2 (2.8%) | 7 (6.0%) |  | 9 (4.8%) |
| **Person you care for being too dependent on you now, n (%)** |  |  | 0.688^1^ |  |
| Not at all | 16 (22.5%) | 27 (23.1%) |  | 43 (22.9%) |
| A little | 23 (32.4%) | 29 (24.8%) |  | 52 (27.7%) |
| Moderately | 15 (21.1%) | 26 (22.2%) |  | 41 (21.8%) |
| Quite a bit | 9 (12.7%) | 23 (19.7%) |  | 32 (17.0%) |
| A lot | 8 (11.3%) | 12 (10.3%) |  | 20 (10.6%) |
| **Person you care for being too dependent in the future, n (%)** |  |  | 0.865^1^ |  |
| Not at all | 14 (19.7%) | 19 (16.2%) |  | 33 (17.6%) |
| A little | 11 (15.5%) | 19 (16.2%) |  | 30 (16.0%) |
| Moderately | 13 (18.3%) | 28 (23.9%) |  | 41 (21.8%) |
| Quite a bit | 17 (23.9%) | 29 (24.8%) |  | 46 (24.5%) |
| A lot | 16 (22.5%) | 22 (18.8%) |  | 38 (20.2%) |
| **Person you care for saying things that upset you, n (%)** |  |  | 0.225^2^ |  |
| Not at all | 29 (40.8%) | 36 (30.8%) |  | 65 (34.6%) |
| A little | 23 (32.4%) | 41 (35.0%) |  | 64 (34.0%) |
| Moderately | 12 (16.9%) | 25 (21.4%) |  | 37 (19.7%) |
| Quite a bit | 7 (9.9%) | 9 (7.7%) |  | 16 (8.5%) |
| A lot | 0 (0.0%) | 6 (5.1%) |  | 6 (3.2%) |
| **Feeling irritable with person you care for, n (%)** |  |  | 0.211^2^ |  |
| Not at all | 15 (21.1%) | 18 (15.4%) |  | 33 (17.6%) |
| A little | 28 (39.4%) | 52 (44.4%) |  | 80 (42.6%) |
| Moderately | 22 (31.0%) | 25 (21.4%) |  | 47 (25.0%) |
| Quite a bit | 5 (7.0%) | 16 (13.7%) |  | 21 (11.2%) |
| A lot | 1 (1.4%) | 6 (5.1%) |  | 7 (3.7%) |
| **Reaching 'breaking point' where you cannot carry on, n (%)** |  |  | 0.372^2^ |  |
| Not at all | 29 (40.8%) | 41 (35.0%) |  | 70 (37.2%) |
| A little | 23 (32.4%) | 41 (35.0%) |  | 64 (34.0%) |
| Moderately | 14 (19.7%) | 16 (13.7%) |  | 30 (16.0%) |
| Quite a bit | 3 (4.2%) | 10 (8.5%) |  | 13 (6.9%) |
| A lot | 2 (2.8%) | 9 (7.7%) |  | 11 (5.9%) |
| **Strains in relationships with family and friends, n (%)** |  |  | 0.064^2^ |  |
| Not at all | 34 (47.9%) | 47 (40.2%) |  | 81 (43.1%) |
| A little | 22 (31.0%) | 32 (27.4%) |  | 54 (28.7%) |
| Moderately | 12 (16.9%) | 20 (17.1%) |  | 32 (17.0%) |
| Quite a bit | 0 (0.0%) | 11 (9.4%) |  | 11 (5.9%) |
| A lot | 3 (4.2%) | 7 (6.0%) |  | 10 (5.3%) |
| **Drifting apart from family and friends, n (%)** |  |  | 0.217^2^ |  |
| Not at all | 28 (39.4%) | 32 (27.4%) |  | 60 (31.9%) |
| A little | 20 (28.2%) | 36 (30.8%) |  | 56 (29.8%) |
| Moderately | 14 (19.7%) | 28 (23.9%) |  | 42 (22.3%) |
| Quite a bit | 3 (4.2%) | 14 (12.0%) |  | 17 (9.0%) |
| A lot | 6 (8.5%) | 7 (6.0%) |  | 13 (6.9%) |
| **Feeling isolated and lonely, n (%)** |  |  | 0.283^1^ |  |
| Not at all | 18 (25.4%) | 21 (17.9%) |  | 39 (20.7%) |
| A little | 25 (35.2%) | 33 (28.2%) |  | 58 (30.9%) |
| Moderately | 12 (16.9%) | 31 (26.5%) |  | 43 (22.9%) |
| Quite a bit | 7 (9.9%) | 19 (16.2%) |  | 26 (13.8%) |
| A lot | 9 (12.7%) | 13 (11.1%) |  | 22 (11.7%) |
| **Not getting enough support from family and friends, n (%)** |  |  | 0.621^1^ |  |
| Not at all | 33 (46.5%) | 52 (44.4%) |  | 85 (45.2%) |
| A little | 16 (22.5%) | 28 (23.9%) |  | 44 (23.4%) |
| Moderately | 11 (15.5%) | 11 (9.4%) |  | 22 (11.7%) |
| Quite a bit | 6 (8.5%) | 16 (13.7%) |  | 22 (11.7%) |
| A lot | 5 (7.0%) | 10 (8.5%) |  | 15 (8.0%) |
| **Concerns about your own financial situation, n (%)** |  |  | 0.776^2^ |  |
| Not at all | 37 (52.1%) | 55 (47.0%) |  | 92 (48.9%) |
| A little | 21 (29.6%) | 32 (27.4%) |  | 53 (28.2%) |
| Moderately | 6 (8.5%) | 15 (12.8%) |  | 21 (11.2%) |
| Quite a bit | 4 (5.6%) | 11 (9.4%) |  | 15 (8.0%) |
| A lot | 3 (4.2%) | 4 (3.4%) |  | 7 (3.7%) |
| **Concerns about care recipient's financial situation, n (%)** |  |  | 0.825^2^ |  |
| Not at all | 39 (54.9%) | 61 (52.1%) |  | 100 (53.2%) |
| A little | 18 (25.4%) | 26 (22.2%) |  | 44 (23.4%) |
| Moderately | 7 (9.9%) | 17 (14.5%) |  | 24 (12.8%) |
| Quite a bit | 5 (7.0%) | 7 (6.0%) |  | 12 (6.4%) |
| A lot | 2 (2.8%) | 6 (5.1%) |  | 8 (4.3%) |
| **Extra costs associated with caregiving, n (%)** |  |  | 0.269^1^ |  |
| Not at all | 34 (47.9%) | 50 (42.7%) |  | 84 (44.7%) |
| A little | 20 (28.2%) | 24 (20.5%) |  | 44 (23.4%) |
| Moderately | 9 (12.7%) | 19 (16.2%) |  | 28 (14.9%) |
| Quite a bit | 6 (8.5%) | 12 (10.3%) |  | 18 (9.6%) |
| A lot | 2 (2.8%) | 12 (10.3%) |  | 14 (7.4%) |
| **Your own physical health, n (%)** |  |  | 0.054^1^ |  |
| Not at all | 15 (21.1%) | 26 (22.2%) |  | 41 (21.8%) |
| A little | 32 (45.1%) | 30 (25.6%) |  | 62 (33.0%) |
| Moderately | 14 (19.7%) | 38 (32.5%) |  | 52 (27.7%) |
| Quite a bit | 7 (9.9%) | 12 (10.3%) |  | 19 (10.1%) |
| A lot | 3 (4.2%) | 11 (9.4%) |  | 14 (7.4%) |
| **Caregiving making your physical health worse, n (%)** |  |  | 0.903^2^ |  |
| Not at all | 20 (28.2%) | 26 (22.2%) |  | 46 (24.5%) |
| A little | 23 (32.4%) | 38 (32.5%) |  | 61 (32.4%) |
| Moderately | 17 (23.9%) | 30 (25.6%) |  | 47 (25.0%) |
| Quite a bit | 8 (11.3%) | 16 (13.7%) |  | 24 (12.8%) |
| A lot | 3 (4.2%) | 7 (6.0%) |  | 10 (5.3%) |
| **Unable to cope with constant anxiety of caring, n (%)** |  |  | 0.373^2^ |  |
| Not at all | 12 (16.9%) | 28 (23.9%) |  | 40 (21.3%) |
| A little | 31 (43.7%) | 35 (29.9%) |  | 66 (35.1%) |
| Moderately | 17 (23.9%) | 28 (23.9%) |  | 45 (23.9%) |
| Quite a bit | 8 (11.3%) | 19 (16.2%) |  | 27 (14.4%) |
| A lot | 3 (4.2%) | 7 (6.0%) |  | 10 (5.3%) |
| **Feeling depressed, n (%)** |  |  | 0.693^2^ |  |
| Not at all | 25 (35.2%) | 30 (25.6%) |  | 55 (29.3%) |
| A little | 25 (35.2%) | 43 (36.8%) |  | 68 (36.2%) |
| Moderately | 14 (19.7%) | 27 (23.1%) |  | 41 (21.8%) |
| Quite a bit | 5 (7.0%) | 12 (10.3%) |  | 17 (9.0%) |
| A lot | 2 (2.8%) | 5 (4.3%) |  | 7 (3.7%) |
| **Unable to see anything positive in your life, n (%)** |  |  | 0.213^2^ |  |
| Not at all | 42 (59.2%) | 58 (49.6%) |  | 100 (53.2%) |
| A little | 20 (28.2%) | 34 (29.1%) |  | 54 (28.7%) |
| Moderately | 8 (11.3%) | 13 (11.1%) |  | 21 (11.2%) |
| Quite a bit | 1 (1.4%) | 6 (5.1%) |  | 7 (3.7%) |
| A lot | 0 (0.0%) | 6 (5.1%) |  | 6 (3.2%) |
| **Lack of sleep due to worry or stress, n (%)** |  |  | 0.368^1^ |  |
| Not at all | 28 (39.4%) | 34 (29.1%) |  | 62 (33.0%) |
| A little | 22 (31.0%) | 33 (28.2%) |  | 55 (29.3%) |
| Moderately | 10 (14.1%) | 25 (21.4%) |  | 35 (18.6%) |
| Quite a bit | 7 (9.9%) | 12 (10.3%) |  | 19 (10.1%) |
| A lot | 4 (5.6%) | 13 (11.1%) |  | 17 (9.0%) |
| **Lack of sleep caused by care recipient keeping you awake, n (%)** |  |  | 0.010^1^ |  |
| Not at all | 37 (52.1%) | 42 (35.9%) |  | 79 (42.0%) |
| A little | 19 (26.8%) | 28 (23.9%) |  | 47 (25.0%) |
| Moderately | 11 (15.5%) | 16 (13.7%) |  | 27 (14.4%) |
| Quite a bit | 2 (2.8%) | 14 (12.0%) |  | 16 (8.5%) |
| A lot | 2 (2.8%) | 17 (14.5%) |  | 19 (10.1%) |
| **Feeling too exhausted to function properly, n (%)** |  |  | 0.110^2^ |  |
| Not at all | 32 (45.1%) | 47 (40.2%) |  | 79 (42.0%) |
| A little | 23 (32.4%) | 37 (31.6%) |  | 60 (31.9%) |
| Moderately | 14 (19.7%) | 16 (13.7%) |  | 30 (16.0%) |
| Quite a bit | 2 (2.8%) | 12 (10.3%) |  | 14 (7.4%) |
| A lot | 0 (0.0%) | 5 (4.3%) |  | 5 (2.7%) |
| **Being treated differently because of care recipient's illness, n (%)** |  |  | 0.011^2^ |  |
| Not at all | 43 (60.6%) | 72 (61.5%) |  | 115 (61.2%) |
| A little | 24 (33.8%) | 22 (18.8%) |  | 46 (24.5%) |
| Moderately | 3 (4.2%) | 12 (10.3%) |  | 15 (8.0%) |
| Quite a bit | 0 (0.0%) | 9 (7.7%) |  | 9 (4.8%) |
| A lot | 1 (1.4%) | 2 (1.7%) |  | 3 (1.6%) |
| **Care recipient accidentally putting you at risk, n (%)** |  |  | 0.963^2^ |  |
| Not at all | 41 (57.7%) | 67 (57.3%) |  | 108 (57.4%) |
| A little | 18 (25.4%) | 31 (26.5%) |  | 49 (26.1%) |
| Moderately | 8 (11.3%) | 10 (8.5%) |  | 18 (9.6%) |
| Quite a bit | 3 (4.2%) | 6 (5.1%) |  | 9 (4.8%) |
| A lot | 1 (1.4%) | 3 (2.6%) |  | 4 (2.1%) |
| **Care recipient being aggressive or threatening toward you, n (%)** |  |  | 0.581^2^ |  |
| Not at all | 56 (78.9%) | 86 (73.5%) |  | 142 (75.5%) |
| A little | 10 (14.1%) | 19 (16.2%) |  | 29 (15.4%) |
| Moderately | 3 (4.2%) | 10 (8.5%) |  | 13 (6.9%) |
| Quite a bit | 2 (2.8%) | 1 (0.9%) |  | 3 (1.6%) |
| A lot | 0 (0.0%) | 1 (0.9%) |  | 1 (0.5%) |
| **Care recipient harming themselves, n (%)** |  |  | 0.348^2^ |  |
| Not at all | 45 (63.4%) | 70 (59.8%) |  | 115 (61.2%) |
| A little | 20 (28.2%) | 26 (22.2%) |  | 46 (24.5%) |
| Moderately | 4 (5.6%) | 14 (12.0%) |  | 18 (9.6%) |
| Quite a bit | 2 (2.8%) | 7 (6.0%) |  | 9 (4.8%) |
| A lot | 0 (0.0%) | 0 (0.0%) |  | 0 (0.0%) |
| **Care recipient entering dangerous situations, n (%)** |  |  | 0.452^2^ |  |
| Not at all | 24 (33.8%) | 42 (35.9%) |  | 66 (35.1%) |
| A little | 29 (40.8%) | 34 (29.1%) |  | 63 (33.5%) |
| Moderately | 10 (14.1%) | 25 (21.4%) |  | 35 (18.6%) |
| Quite a bit | 5 (7.0%) | 12 (10.3%) |  | 17 (9.0%) |
| A lot | 3 (4.2%) | 4 (3.4%) |  | 7 (3.7%) |
| **Care recipient deterioration threatening their safety, n (%)** |  |  | 0.947^1^ |  |
| Not at all | 18 (25.4%) | 27 (23.1%) |  | 45 (23.9%) |
| A little | 23 (32.4%) | 35 (29.9%) |  | 58 (30.9%) |
| Moderately | 18 (25.4%) | 30 (25.6%) |  | 48 (25.5%) |
| Quite a bit | 7 (9.9%) | 16 (13.7%) |  | 23 (12.2%) |
| A lot | 5 (7.0%) | 9 (7.7%) |  | 14 (7.4%) |
| ^1^Pearson's Chi-squared test | | | | |
| ^2^Fisher's exact test | | | | |

Responses to 32 items of the Carer Well-Being and Support Questionnaire (CWS) in the “well-being” section are presented as n (%) among caregivers of individuals with moderate-to-severe versus mild or absent nighttime behaviors. Between-group comparisons were performed using Pearson chi-square or Fisher exact tests, as appropriate. All comparisons were exploratory, and p-values were not adjusted for multiple comparisons. NTB = nighttime behaviors.

Supplementary Table S2: Individual NPI-Q domains and caregiver burden, comparing moderate/severe vs mild/absent symptoms

| NPI-Q domain | Moderate/ severe, n (%) | Median sZBI: Mild/ absent | Median sZBI: Moderate/ severe | Unadjusted beta | p-value | FDR-adjusted p |
| --- | --- | --- | --- | --- | --- | --- |
| Anxiety | 76 (40.4%) | 18.0 | 21.5 | 4.8 | 0.00005 | 0.00055 |
| Disinhibition | 34 (18.1%) | 19.0 | 23.0 | 4.0 | 0.00913 | 0.02738 |
| Agitation/ aggression | 55 (29.3%) | 19.0 | 22.0 | 3.9 | 0.00276 | 0.01394 |
| Irritability/ lability | 54 (28.7%) | 18.5 | 21.0 | 3.8 | 0.00349 | 0.01394 |
| Nighttime behaviors | 117 (62.2%) | 18.0 | 21.0 | 2.9 | 0.01690 | 0.04056 |
| Delusions | 61 (32.4%) | 19.0 | 20.0 | 2.8 | 0.02826 | 0.05652 |
| Aberrant motor behavior | 59 (31.4%) | 19.0 | 19.0 | 2.0 | 0.12460 | 0.20886 |
| Depression/ dysphoria | 85 (45.2%) | 19.0 | 20.0 | 1.8 | 0.13924 | 0.20886 |
| Hallucinations | 84 (44.7%) | 19.0 | 20.0 | 1.4 | 0.25091 | 0.33454 |
| Apathy/ indifference | 119 (63.3%) | 19.0 | 19.0 | −0.2 | 0.86436 | 0.86436 |
| Appetite/ eating changes | 55 (29.3%) | 20.0 | 18.0 | −0.6 | 0.65165 | 0.71089 |
| Elation/ euphoria | 6 (3.2%) | 19.0 | 17.5 | −1.6 | 0.63726 | 0.71089 |

Each of the 12 Neuropsychiatric Inventory Questionnaire (NPI-Q) symptom domains was evaluated separately for its association with caregiver burden, measured using the shortened Zarit Burden Interview (sZBI). For each domain, participants were categorized as having moderate-to-severe symptoms (NPI-Q severity score ≥2) or mild/absent symptoms (severity score 0-1). Prevalence is reported as the number and percentage of participants with moderate-to-severe symptoms. sZBI scores are presented as medians for each symptom-severity group. Unadjusted β coefficients represent the mean difference in sZBI score associated with moderate-to-severe symptoms relative to mild/absent symptoms, estimated using separate univariable linear regression models. Positive β coefficients indicate greater caregiver burden among those with moderate-to-severe symptoms. P-values were adjusted for 12 comparisons using the Benjamini-Hochberg false discovery rate (FDR) procedure. All analyses included 188 patient-caregiver dyads.

Supplementary Table S3: Association between moderate-to-severe nighttime behaviors and caregiver burden before and after adjustment for individual neuropsychiatric symptoms and patient clinical characteristics.

| **Characteristic** | **Unadjusted** | | | **Adjusted for individual symptoms/ patient characteristics** | | |
| --- | --- | --- | --- | --- | --- | --- |
|  | **Beta** | **95% CI** | **p-value** | **Beta** | **95% CI** | **p-value** |
| Nighttime behaviors |  |  |  |  |  |  |
| Mild/Absent | — | — |  | — | — |  |
| Moderate/Severe | 2.9 | 0.53, 5.3 | 0.017 | 1.5 | -0.93, 3.9 | 0.2 |
| Moderate/severe anxiety |  |  |  | 3.5 | 1.2, 5.9 | 0.004 |
| Moderate/severe disinhibition |  |  |  | 1.2 | -2.0, 4.5 | 0.4 |
| Moderate/severe agitation/aggression |  |  |  | 1.5 | -1.2, 4.3 | 0.3 |
| Moderate/severe irritability/lability |  |  |  | 1.8 | -0.90, 4.6 | 0.2 |
| Patient age (years) |  |  |  | -0.09 | -0.23, 0.06 | 0.2 |
| Patient sex |  |  |  |  |  |  |
| Female |  |  |  | — | — |  |
| Male |  |  |  | -1.7 | -4.5, 1.2 | 0.2 |
| ADEPT ADL dependence score |  |  |  | -0.02 | -0.16, 0.12 | 0.8 |
| Fluctuation severity |  |  |  | 0.45 | -0.93, 1.8 | 0.5 |

Univariable and multivariable linear regression models examined the association between nighttime-behavior severity and caregiver burden, measured using the shortened Zarit Burden Interview (sZBI), among individuals with dementia with Lewy bodies (DLB). Nighttime behaviors and other neuropsychiatric symptom domains were assessed using the Neuropsychiatric Inventory Questionnaire (NPI-Q) and categorized as moderate-to-severe (severity score ≥2) versus mild or absent (severity score 0–1). The unadjusted model included nighttime-behavior severity alone. The multivariable model additionally included moderate-to-severe anxiety, disinhibition, agitation/aggression, and irritability/lability, as well as patient age, sex, functional dependence (ADEPT ADL score), and cognitive fluctuation severity. Mild/absent symptoms and female sex served as reference categories. All tests were two-sided, and p-values for this exploratory multivariable analysis were not adjusted for multiple comparisons.
